# Acute stress response in patients with depression considering their contact with the suffering of loved ones: Study design and optimization of non-verbal behavior evaluation

**DOI:** 10.64898/2026.12.08.26369946

**Authors:** Jezova Daniela, Vancova Annamaria, Elyasi Gomari Zolfa, Valkucakova Vanda, Reinerova Maria, Patus Dominik, Izakova Lubomira

**Affiliations:** Institute of Experimental Endocrinology, Biomedical Research Center, Slovak Academy of Sciences, Bratislava, Slovakia; Department of Psychiatry, Faculty of Medicine, Comenius University and University Hospital Bratislava, Bratislava, Slovakia; Department of Pharmacology and Toxicology, Faculty of Pharmacy, Comenius University in Bratislava, Bratislava, Slovakia

**Author notes:** Corresponding author: prof. Daniela Jezova, PharmD Institute of Experimental Endocrinology Biomedical Research Center, Slovak Academy of Sciences Dubravska cesta 9, 845 05 Bratislava, Slovakia. Shared first authorship (Jezova Daniela, Vancova Annamaria, Elyasi Gomari Zolfa).

## Abstract

In stress research, changes in non-verbal behavior represent an underrated component of the stress response. Non-verbal behavior is particularly important in settings focused on emotionally adverse events, such as social pain. Here, we aim to enrich future stress research by appropriately evaluating non-verbal behavior and to incorporate it into an ongoing study. The ongoing study is based on the suggestion that observation of severe suffering of close relatives and friends represents a form of social pain that negatively affects both mental state and stress coping. It is expected that the influence of social pain will be manifested more strongly in patients with depressive disorder than in healthy subjects. The video recordings obtained from healthy women undergoing a socially evaluated cold pressor test (3 min) were assessed using both manual and digital approaches. As the results show, changes in non-verbal behaviors during acute psychosocial stress, as assessed by the two evaluation approaches, are mainly, though not entirely, consistent. There was a significant positive correlation between the data measured by the two approaches across most behavioral parameters. Based on the results of this pilot investigation, we plan to use both manual and digital methods for evaluating non-verbal behavior in the final assessment of the ongoing study mentioned above. The stress research in relation to mental disorders will certainly be enriched by putting more attention to non-verbal behavior.

## 1. Introduction

Acute neuroendocrine responses to stress stimuli and, consequently, coping with repeated and chronic stress situations are, among others, determined by the individual’s previous experience with severe stressors. An intensively investigated field is the impact of childhood adversity on mental and somatic health later in life (Bhutta et al., 2023; Filetti et al.,2024). Long-term negative effects of surviving a traumatic experience that can lead to the development of psychopathological states, such as post-traumatic stress disorder (PTSD), have been investigated for a long time, and an increase in the incidence of PTSD during COVID-19 pandemics has been reported (Zhang et al., 2021).

Less attention has been paid to the possible outcomes of recently (last 2-3 years) indirectly experiencing others’ stressful situations. Observation of severe suffering of close relatives and friends is a form of social pain, which may negatively affect mental state and stress coping. Psychological studies have shown that observing the physical pain of another person activates the same brain areas in the observer as in the person experiencing the pain (Lamm et al. 2011; Eisenberger 2012). However, data assessing the hormonal response to stress stimuli in observers of others’ suffering is almost completely lacking in the available literature. Romero-Martinez and Moya-Albiol (2017) reported reduced cortisol levels in a psychosocial stress model involving public speaking among caregivers of patients with chronic diseases. These results suggest that observing others’ suffering may influence how people cope with stressful situations.

Depression is a severe mental disorder. Despite promising advances in neuroscience, the etiopathogenesis of depression is still not sufficiently understood. So far, there are no biological markers specific to depression that could be used for diagnosis and treatment. Stress effects are clearly proven risk factors for the development and course of depressive disorder. Recent findings suggest a serious impact of social events (Razzak et al., 2019; Haehner et al., 2024; Gulbaz et al.,2025). Accordingly, psychosocial stress models are the best choice of stress paradigms to test acute neuroendocrine stress responses. With respect to its mild intensity, the socially evaluated cold pressor test, used in our previous studies (Buzgoova et al., 2020), is appropriate for examinations in patients with major depressive disorder.

In stress research, changes in non-verbal behavior represent an underrated component of the stress response. Non-verbal behavior is particularly important in settings focused on emotionally adverse events, such as social pain. Here, we aim to enrich future stress research by appropriately evaluating non-verbal behavior and to incorporate it into an ongoing study. We propose the existence of different neuroendocrine and behavioral changes induced by acute stress paradigms in patients with depressive disorder compared to healthy subjects. The main hypothesis to be tested is that observation of severe suffering of close relatives and friends represents a form of social pain that negatively affects both mental state and stress coping. It is expected that the influence of social pain will be manifested more strongly in patients with depressive disorder than in healthy subjects. Due to the more frequent occurrence of depressive disorders in females, we are performing the study in women. In addition to hormonal changes, alterations in non-verbal behavior appear to be useful supplementary components of the stress response (Romanova et al. 2022). The study is ongoing, and here we present the design and evaluation of two methodological approaches (manual versus digital) for use in the final data evaluation.

### 1.1. Ethical aspects of the studies

The study was approved by the Ethics Committee of the Bratislava Self-Governing Region under the number 7623/2023/HF on May 16, 2023. Participants are provided with detailed information about the study and are asked to sign written consent to participate.

The study was preregistered at ISRCTN (https://doi.org/10.1186/ISRCTN12025504).

### 1.2. Study design

This is an ongoing prospective observational case-control clinical study. The research includes female patients suffering from a depressive disorder (at least 50) and healthy volunteers (at least 50) without a history of mental disorder, meeting other inclusion criteria (reproductive age, normal BMI). This is being assessed at the Department of Psychiatry, Faculty of Medicine, Comenius University, and University Hospital Bratislava, according to ICD-10. Healthy volunteers are matched by sex, age, and BMI to the patients. The exclusion criteria include severe somatic disease, endocrinopathy, organic brain damage, and substance abuse. Both patients with depression and healthy volunteers will be stratified according to their experience or lack of experience with empathic social pain induced by observation and compassion with severe suffering of close relatives or friends in the last 2 years.

The study is performed in two sessions. During the FIRST VISIT, a structured interview is conducted, and adherence to inclusion and exclusion criteria is assessed. Several scales and questionnaires (Modified Social Adjustment Scale – SAS-M. own questionnaire for social pain evaluation) are administered. The SECOND VISIT is conducted at the Research Clinic of the BMC SAS. Participants are administered additional questionnaires (State-Trait Anxiety Inventory – STAI 1, 2, Basic Empathy Scale – BES, Beck Depression Inventory – BDI). After control measurements and sampling, subjects undergo a socially evaluated cold pressor test. Before, immediately after, and in the post-stress phase, saliva samples are collected, and measurements of blood pressure and heart rate are taken. Subsequently, participating women are exposed to the Stroop test as a mental stressor, and saliva collection and measurements of hemodynamic parameters are repeated. The heart rate variability (HRV) is recorded continuously using Polar H10 chest strap.

## 2. Methods

### 2.1. Socially evaluated cold pressor test

The stress model was conducted as described previously (Buzgoova et al., 2020), with a cold exposure duration of 3 min. The social pressure component of the procedure was achieved by the presence of three researchers closely observing participants’ performance while keeping their hands up to the wrist in ice water. The participants were encouraged to look at their own faces in a notebook in front of them, making recordings for evaluation of non-verbal behavior.

### 2.2. Manual assessment of non-verbal behavior

Non-verbal behavioral responses were assessed through offline analysis of video recordings. Facial expressions and other behavioral patterns were classified in accordance with the Ethological Coding System for Interviews (ECSI) established by Troisi (1999). The evaluation comprised two quantitative measures. The first involved determining the duration of each distinct behavioral pattern throughout the three-minute ice-cold water hand immersion period. The second focused on the frequency of each behavioral pattern within the same observation interval. Six main categories of non-verbal behavior were examined: displacement, flight, affiliation, prosocial behavior, submission, and assertion. The specific behavioral patterns assigned to each category, along with their detailed descriptions, are provided in Table 1.

**Table 1.**
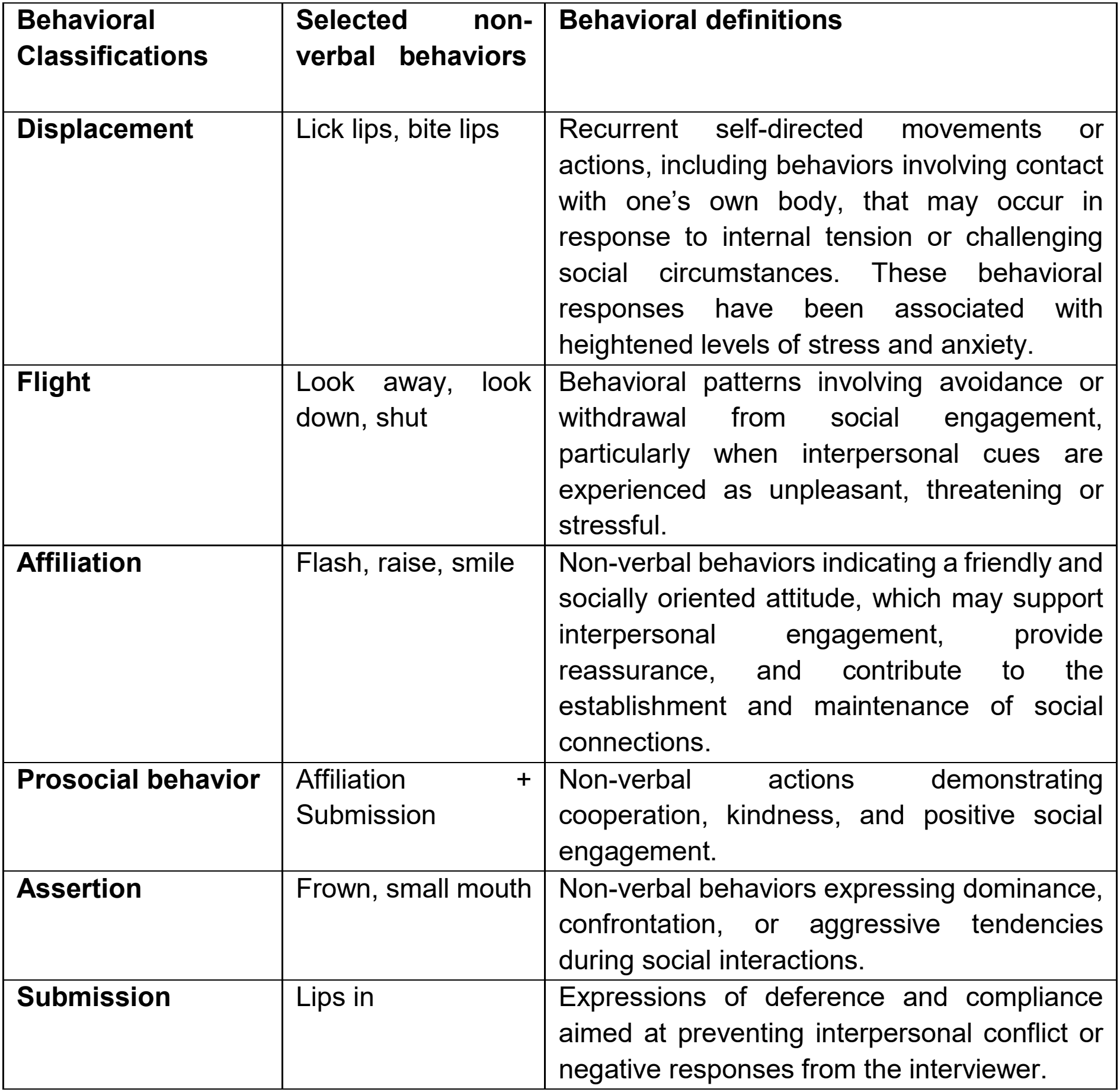
Definitions and classification of non-verbal behavioral categories based on the ethological coding system of Troisi (1999)

| **Behavioral Classifications** | **Selected non-verbal behaviors** | **Behavioral definitions** |
|---|---|---|
| **Displacement** | Lick lips, bite lips | Recurrent self-directed movements or actions, including behaviors involving contact with one’s own body, that may occur in response to internal tension or challenging social circumstances. These behavioral responses have been associated with heightened levels of stress and anxiety. |
| **Flight** | Look away, look down, shut | Behavioral patterns involving avoidance or withdrawal from social engagement, particularly when interpersonal cues are experienced as unpleasant, threatening or stressful. |
| **Affiliation** | Flash, raise, smile | Non-verbal behaviors indicating a friendly and socially oriented attitude, which may support interpersonal engagement, provide reassurance, and contribute to the establishment and maintenance of social connections. |
| **Prosocial behavior** | Affiliation + Submission | Non-verbal actions demonstrating cooperation, kindness, and positive social engagement. |
| **Assertion** | Frown, small mouth | Non-verbal behaviors expressing dominance, confrontation, or aggressive tendencies during social interactions. |
| **Submission** | Lips in | Expressions of deference and compliance aimed at preventing interpersonal conflict or negative responses from the interviewer. |

### 2.3. Digital analysis of non-verbal behavior

Facial behavior was analyzed using Py-Feat v.2.1.1, an open-source Python toolbox for automated facial expression analysis (Cheong et al., 2023). Action units (AU) and facial blendshape coefficients were processed using custom Python scripts in Jupyter Notebook. The analysis assumed a recording rate of 30 frames per second. A frame was classified as active when its score exceeded value 0.5. A behavior episode consisted of 10 consecutive active frames; this differed for closed eyes and raise. No gaps were permitted for the episode. For each recording, the number of episodes and total duration were calculated separately. Look down and look away represented eye movements without adjustment for head orientation or position. The exact feature combinations and minimum episode durations are presented in Table 2.

**Table 2.** Operational definitions of automated behavioral measures.

| **Behavioral Classifications** | **Selected non-verbal behaviors** | **Frame-level activation rule** | **Minimum qualifying run for episode** |
|---|---|---|---|
| **Displacement** | Lick-lips | AU25 >0.5 AND (AU26 >0.5 OR jawOpen >0.5) AND (AU23 >0.5 OR mouthFunnel >0.5) | ≥10 frames; 0.333 s |
|  | Bite-lips | (AU28 >0.5 OR mouthRollLower >0.5 OR mouthRollUpper >0.5) AND (AU17 >0.5 OR AU24 >0.5 OR mouthPressLeft >0.5 OR mouthPressRight >0.5) | ≥10 frames; 0.333 s |
| **Flight** | Look down | Mean of eyeLookDownLeft and eyeLookDownRight >0.5 | ≥10 frames; 0.333 s |
|  | Look away | Mean of eyeLookOutLeft and eyeLookOutRight >0.5 | ≥10 frames; 0.333 s |
|  | Shut eyes | Minimum of eyeBlinkLeft and eyeBlinkRight >0.5 | ≥60 frames; 2.000 s |
| **Affiliation** | Flash | Maximum of browInnerUp, browOuterUpLeft and browOuterUpRight >0.5 | ≥10 frames inclusive; 0.333 s |
|  | Raise | Maximum of browOuterUpLeft and browOuterUpRight >0.5 | ≥60 frames inclusive; 2s |
|  | Smile | Mean of mouthSmileLeft and mouthSmileRight >0.5 | ≥10 consecutive active frames; 0.333 s |
| **Assertion** | Frown | AU04 >0.5 | ≥10 frames; 0.333 s |
|  | Small-mouth | Maximum of mouthPucker and mouthFunnel >0.5 | ≥10 frames; 0.333 s |
| **Submission** | Lips in | Maximum of mouthRollUpper, mouthRollLower, mouthPressLeft and mouthPressRight >0.5 | ≥10 frames; 0.333 s |

### 2.4. Statistical analysis

The facial behavior of 10 women was analyzed. Combinations of AUs and blendshape coefficients were used as operational approximations of the corresponding manually coded behavior categories with reference to the ECSI, because selected features were not direct outputs of automated analysis as shown in Table 2. The data did not show a normal distribution and were correlated using the nonparametric Spearman’s rank correlation coefficient. The p-values less than 0.05 were considered significant.

## 3. Results

### 3.1. Manual assessment of non-verbal behavioral responses

The descriptive statistics for each behavioral category are presented as mean ± standard deviation (SD). Manual evaluation of non-verbal behavioral responses revealed distinct patterns in the frequency and duration of the six behavioral categories among the 10 female participants. Prosocial behavior was the most frequently observed category, with a mean frequency of 13.6 ± 10 events per participant. Flight behavior was also relatively frequent (9.1 ± 5.5), followed by affiliation (6.90 ± 6.6) and submission (6.7 ± 4.2). In contrast, displacement (2.6 ± 4.2) and assertion (2.2 ± 4.8) were observed less frequently. Regarding duration of behavior, prosocial behavior demonstrated the highest mean duration (164.8 ± 20.3), followed by submission (142 ± 35.8). Considerably shorter durations were observed for affiliation (22.74 ± 19) and flight behavior (21.8 ± 14.6). Assertion (5.3 ± 11.4) and displacement (3.3 ± 5.1) represented the behavioral categories with the lowest mean durations. Notably, assertion and displacement were observed in only four of the ten participants, whereas all participants exhibited prosocial, flight, and submission behaviors. Affiliation was observed among nine participants.

### 3.2. Digital assessment of non-verbal behavioral responses

In the digital analysis, affiliative (15.0 ± 16.8 episodes; 25.6 ± 33.2 s) and prosocial behaviors (15.8 ± 16.6 episodes; 26.67 ± 32.87s), mainly represented by smiling and eyebrow movements, were prominent. Flight behaviors, including looking away and looking down, were the most frequent (24.0 ± 24.6 episodes; 18.9 ± 18.8 s), with considerable variability between participants. In contrast, submissive (0.8 ± 1.5 episodes; 1.1 ± 2.6 s), assertive (1.2 ± 2.9 episodes; 1.1 ± 2.5 s), and displacement behaviors (0.8 ± 1.2 episodes; 1.1 ± 2.4 s) were relatively rare and shorter in duration.

### 3.3. Correlation analyses of manual and automated assessments of non-verbal behavior

Correlation analyses of manual and automated assessments of non-verbal behavior frequency and duration across the six behavioral categories are presented in Table 3. Selected associations including affiliation frequency, affiliation duration prosocial frequency and prosocial duration, are illustrated in Figure 1.

**Table 3.** Correlation analyses of manual and automated assessments of non-verbal behavioral frequency and duration.

| **Behavioral category** | **Frequency** |  | **Duration** |  |
|  | **correlation coefficient** | **p value** | **correlation coefficient** | **p value** |
|---|---|---|---|---|
| Affiliation | 0.658 | **0.039** | 0.571 | 0.084 |
| Assertion | 0.792 | **0.006** | 0.702 | **0.024** |
| Displacement | 0.747 | **0.013** | 0.673 | **0.033** |
| Flight | 0.661 | **0.044** | 0.855 | **0.004** |
| Prosocial | 0.750 | **0.012** | -0.818 | **0.007** |
| Submission | -0.023 | 0.950 | -0.052 | 0.886 |

**Figure 1.**
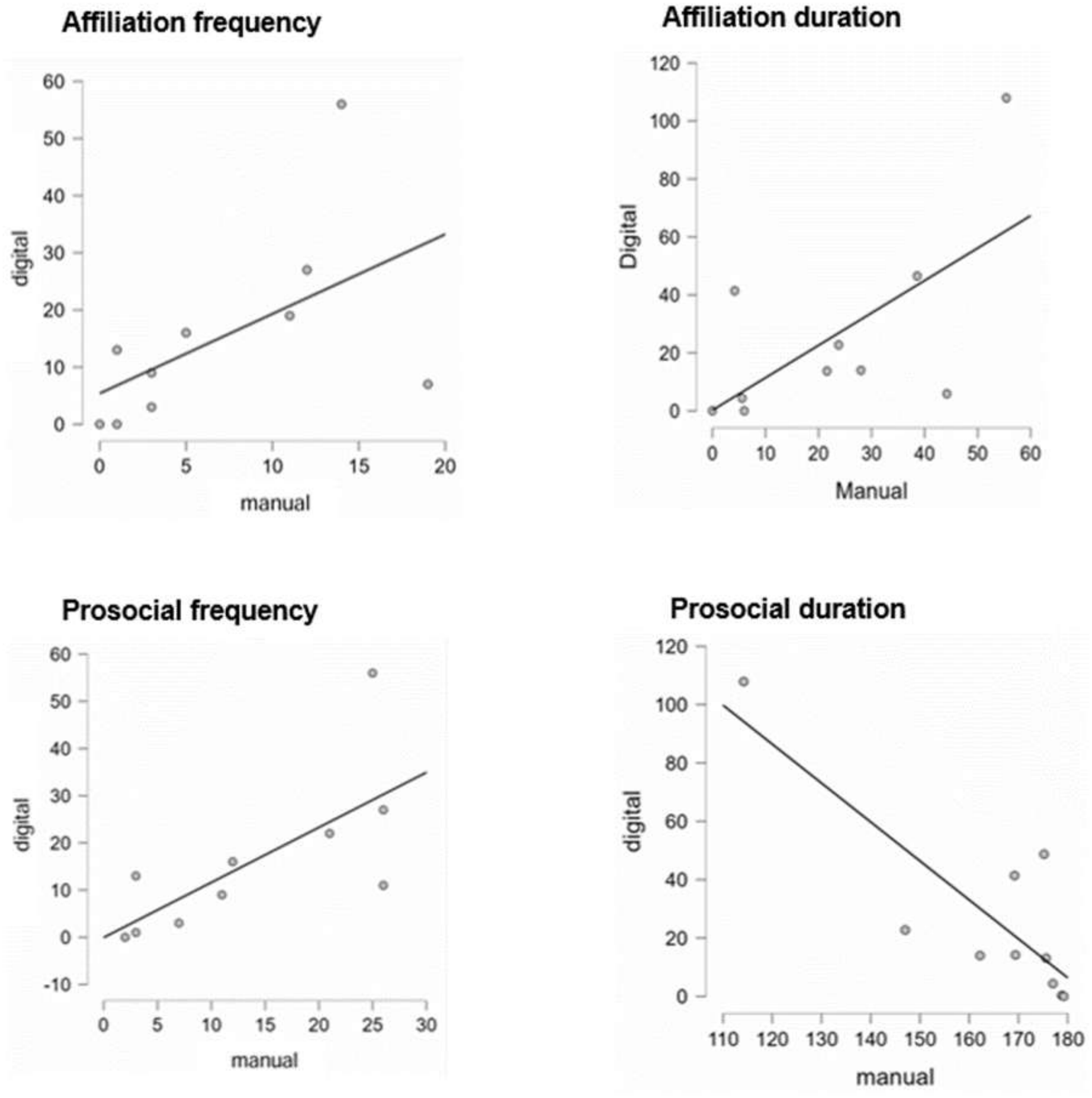
Selected Spearman correlations between manual and automated assessment of non-verbal behavior.

Spearman’s correlation analysis revealed significant positive associations between manual Troisi coding and automated Py-Feat analysis for the frequency of affiliative, assertive, displacement, flight, and prosocial behaviors. Regarding behavior duration, significant positive correlations were observed for assertive, displacement, and flight behaviors, with the strongest association found for flight behavior. In contrast, prosocial behavior duration showed a significant negative correlation between the two methods. No significant correlations were found for submissive behavior in either frequency or duration, or for affiliative behavior duration.

## 4. Discussion

The present results show that manual and digital evaluations of non-verbal behavior during an acute stress procedure led to similar, though not identical, findings. Affiliative, prosocial, and flight behaviors predominated in both manual and automated analyses, whereas submissive, assertive, and displacement behaviors were less frequently detected. The results suggest that the used specific digital analysis setup captures several behavioral categories similarly to manual coding, particularly in terms of frequency of occurrence, while consistency in duration varies across categories.

The most frequently observed behaviors in the present study in healthy women are those indicating friendly, socially oriented attitudes and positive social engagement (affiliation, prosocial) as well as behavioral patterns involving avoidance or withdrawal from social engagement (flight). This is partly consistent with the results of a previous study (Romanova et al. 2022), which, however, was performed in male subjects and evaluated non-verbal behavior during a shorter socially evaluated cold pressor test (2 minutes) using the manual approach (Troise 1999). That study focused on stress perception and hormone release, and provided evidence that the expression of individual behavioral categories was influenced by subjective stress perception. Subjects with high stress perception exhibited a longer duration of affiliative behavior and more frequent occurrence of flight behavioral patterns compared to those with low stress perception (Romanova et al. 2022). Consistently, other studies evaluating non-verbal behaviors during other acute stress paradigms using a manual approach showed the importance of anxiety (Mohiyeddini and Semple 2013; Villada et al. 2014; Monteleone et al. 2022). A deeper interpretation of changes in non-verbal behavioral patterns is beyond the scope of the present pilot study, which focuses only on comparing two methodological approaches to non-verbal behavior evaluation in a psychosocial stress model in women.

The digital approach used in the present study is based on Py-Feat, an open-source Python toolbox for automated facial expression analysis, which serves as the methodological foundation for its use in research (Cheong et al., 2023). The digital approaches are being developed and tested, for example, by measuring action unit activity in facial video recordings of participants observing negative and positive dynamic facial expressions (Hsu et al., 2026). Another recent study compared three algorithms of automated facial expression analysis in autistic children (Manelis-Baram et al. 2025). So far, the automated approaches have not been broadly used in acute stress models. The results of the present study provide first signs of the usefulness of digital approaches in stress research, which, of course, need to be further developed in larger studies.

A surprising finding is the only significant negative correlation observed between the values obtained by manual and those by digital methodology, namely in the case of the duration of prosocial behaviors. Regarding the frequency of prosocial behaviors, the correlation between the two methods was positive. One possible explanation is that manual coding considers the overall episodes of duration of prosocial behavior, whereas digital analysis may capture only specific facial responses associated with these behaviors. Therefore, longer behavioral episodes do not necessarily correspond to greater manually detected facial activity, which may account for the inverse relationship between the two measures.

The findings observed in the present pilot study do not allow any general conclusions. Nevertheless, the results allow us to suggest the usefulness of an automated approach in evaluating non-verbal coping strategies in acute stress situations. The changes in non-verbal behaviors during acute psychosocial stress, as assessed by the two evaluation approaches, are mainly, though not entirely, consistent. Assessing non-verbal behavior as a component of the stress response and as part of coping strategies using both methods simultaneously is likely to yield a more complete picture of individual differences. Based on the results of this pilot investigation, we plan to use both manual and digital evaluation of non-verbal behavior in the final evaluation of the ongoing study in patients with depression and healthy women considering social pain described in this paper. The stress research in relation to mental disorders will certainly be enriched by putting more attention to non-verbal behavior.

## Data Availability

All data produced in the present study are available upon reasonable request to the authors.

